# WAW-TACE-2: A Multiparametric MRI Dataset of Hepatocellular Carcinoma with Tumor Segmentations and Outcomes after Chemoembolization

**DOI:** 10.64898/2026.12.01.26369430

**Authors:** Zuzanna Wojtczak, Katarzyna Pierzkała, Belgutei Tsevegmed, Jan Łuczak, Krzysztof Gibiński, Krzysztof Lamparski, Krzysztof Korzeniowski, Jan Stypułkowski, Tadeusz Wróblewski, Katarzyna Mech, Paweł Nyckowski, Krzysztof Bartnik

## Abstract

**Background:** Publicly available multiparametric MRI datasets linking pretreatment imaging, expert tumor segmentations, and longitudinal clinical outcomes in hepatocellular carcinoma (HCC) remain scarce.

**Purpose:** To describe and technically validate WAW-TACE-2, a multiparametric MRI dataset of patients with HCC treated with transarterial chemoembolization (TACE).

**Materials and Methods:** This retrospective, single-center study included 204 patients with treatment-naive HCC who underwent liver MRI within 90 days before first TACE between 2014 and 2025. Deidentified MRI series were released in native and coregistered spaces. Two radiologists independently segmented up to three lesions per patient, followed by targeted quality control. Automated multiorgan segmentations were generated using TotalSegmentator MRI. Imaging data were linked to baseline clinical and laboratory variables, prognostic scores, longitudinal imaging and treatment records, and registry-verified survival outcomes.

**Results:** The dataset comprises 2,745 native-space and 1,883 coregistered MRI series, 636 expert tumor masks representing 318 lesions segmented by two radiologists, and 10,200 automated organ-mask files covering 50 anatomical labels per patient. Operationally complete native-space MRI protocols were available for 184 patients (90.2%). Across 318 matched segmentation pairs, median postreview Dice similarity coefficient was 0.933 (interquartile range, 0.897-0.949), and median 95th-percentile Hausdorff distance was 1.82 mm. Longitudinal follow-up comprised 1,420 records, including 729 imaging and 691 treatment events. Median overall survival was 46.2 months (95% confidence interval, 35.0-57.0 months), and median follow-up was 41.5 months.

**Conclusion:** WAW-TACE-2 provides a longitudinally annotated HCC MRI dataset integrating paired expert tumor segmentations, automated multiorgan masks, clinical characteristics, and survival outcomes. The resource supports quantitative imaging, segmentation benchmarking, radiomics, and artificial intelligence research on imaging-based outcome prediction after TACE. The dataset is openly available on Zenodo under a Creative Commons Attribution-NonCommercial 4.0 International (CC BY-NC 4.0) license (https://doi.org/10.5281/zenodo.24542854).

## Introduction

Hepatocellular carcinoma (HCC) is a major cause of cancer-related mortality worldwide (1). Transarterial chemoembolization (TACE) is an established treatment for unresectable HCC without extrahepatic spread, but outcomes vary with tumor burden, liver function, and subsequent treatment (2,3). MRI is integral to HCC management, providing multiparametric information on tumor vascularity, diffusion restriction, hepatobiliary phase signal, and background liver parenchyma (4,5). These features support the development of imaging biomarkers and artificial intelligence tools for outcome prediction and treatment-response assessment (6). However, publicly available pretreatment MRI datasets linking tumor annotations with clinical characteristics and longitudinal outcomes remain scarce (7–12) (Table S7).

The purpose of this study was to describe WAW-TACE-2, a publicly available HCC-specific dataset integrating pretreatment multiparametric MRI, independent tumor segmentations from two readers, automated multiorgan segmentations, baseline clinical characteristics, longitudinal treatment and imaging records, and survival outcomes.

## Materials and Methods

This retrospective, single-center study included consecutive patients evaluated between 2014 and 2025. The ethics committee approved data collection and sharing of deidentified data (AKBE/264/2026) and waived written informed consent for both.

Nine patients also appeared in the earlier CT-based WAW-TACE dataset (10), but no images or segmentations are shared between the two resources.

### Patient Selection

Patients were eligible if they had treatment-naive HCC established by diagnostic imaging (Liver Imaging Reporting and Data System [LI-RADS] category LR-5 [5]) or histopathologic confirmation and had liver MRI within 90 days before first TACE. Exclusions were prior liver-directed treatment, inadequate imaging quality, extrahepatic metastases, a systemic disease affecting survival, or a non-HCC indication for TACE (Figure 1).

**Figure 1.**
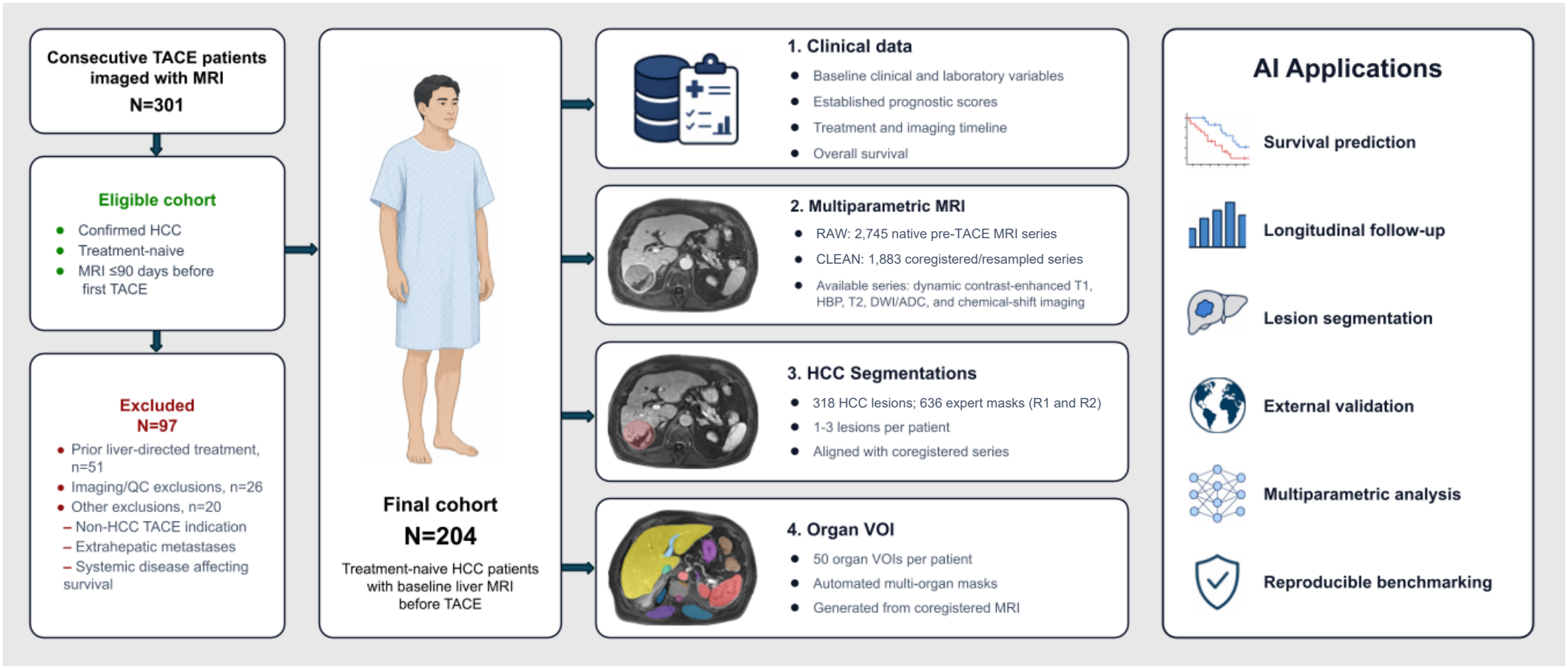
Dataset overview and cohort flow. Consecutive patients who underwent liver MRI before transarterial chemoembolization were screened for eligibility, resulting in the final treatment-naive hepatocellular carcinoma cohort. WAW-TACE-2 integrates clinical variables, prognostic scores, treatment and imaging timelines, survival outcomes, native and coregistered/resampled multiparametric MRI series, expert tumor masks, and automated multiorgan volumes of interest. These resources support artificial intelligence applications including survival prediction, longitudinal follow-up analysis, lesion segmentation, external validation, multiparametric analysis, and reproducible benchmarking.

Eligibility was determined at the patient level. An additional annotated lesion could have a lower or unassignable imaging category; a patient-level histopathology flag does not indicate that each annotated lesion was sampled.

### TACE Technique

Conventional TACE involved selective administration of a doxorubicin and iodized oil mixture into arteries supplying the tumor, followed by gelatin sponge embolization. Subsequent treatment was determined by a multidisciplinary tumor board according to imaging findings and clinical eligibility.

### Clinical Data

Baseline clinical and laboratory variables and prognostic scores (13–18) are defined in Table S1. Overall survival was defined as the interval from first TACE to death from any cause, with vital status verified against national population registry data. Patients without a recorded death were censored at the last documented follow-up. Follow-up continued after liver transplantation or surgical resection. Median overall survival and corresponding 95% confidence intervals (CIs) were estimated using the Kaplan–Meier method, and median follow-up was estimated using the reverse Kaplan–Meier method.

Imaging and treatment dates were recorded relative to first TACE. A locally deployed large language model (Gemma 4 12B, Google) assisted preliminary annotation and English-language summarization of imaging reports. All annotations were manually validated against source clinical documentation, including treatment response, disease activity, and longitudinal disease course. Reports, dates, and modalities were additionally verified for 33 external examinations. Follow-up annotations were report-based and were not used to estimate progression-free survival.

### MRI Acquisition and Data Processing

MRI protocols varied across scanners and contrast agents. Operational completeness for RAW required two chemical-shift series, precontrast imaging, three dynamic phases, and one delayed series. Acquisition timing relative to precontrast imaging and diffusion b values were derived from available metadata (Tables S2–S5). AFTER05MIN may represent a delayed or transitional phase, depending on the contrast agent.

Deidentified MRI series were released in Neuroimaging Informatics Technology Initiative (NIfTI) format in native (RAW) and coregistered (CLEAN) spaces. The series used by the first reader for tumor segmentation served as the registration reference. CLEAN images have series-specific voxel grids; diffusion-weighted imaging and apparent diffusion coefficient maps are available only in RAW. Registration implementation and interpolation settings could not be fully verified, and transforms are not provided. Registration quality control combined automated liver-mask overlap screening and targeted visual review (Technical Validation).

### Segmentations

Two radiologists independently segmented up to three tumors per patient using 3D Slicer (version 5.4.0) (19). Reader 1 (R1) had 8 years of abdominal radiology experience, including 4 years in medical image segmentation, and reader 2 (R2) had 12 years of abdominal radiology experience. R1 selected the phase providing the clearest tumor boundaries, most commonly the late arterial phase. R2 received lesion localization and numbering information but was blinded to R1 contours during initial segmentation.

Interreader agreement was assessed using the Dice similarity coefficient, 95th-percentile Hausdorff distance (HD95), and absolute volume difference. Selected segmentation pairs underwent targeted quality control with R1 contours available to R2, as detailed in the Technical Validation supplement. Automated multiorgan segmentations were generated using TotalSegmentator MRI (20,21) from one coregistered contrast-enhanced series per patient (CE02 or, when unavailable, CE01). No manual corrections were applied to the organ masks.

## Results

Of 301 patients screened, 97 were excluded: 51 for previous treatment, 26 for imaging quality or eligibility, and 20 for other reasons (Figure 1).

### Clinical Data

The cohort comprised 204 patients (median age, 71 years; interquartile range [IQR], 64–77 years; 162 men). Among 203 patients with available Barcelona Clinic Liver Cancer staging, 155 had stage A and 48 had stage B disease (Table 1). Histopathologic confirmation was available for 88 patients. Of 318 annotated lesions, 264 were LR-5, 40 LR-4, four LR-3, one LR-M, and nine unclassified.

**Table 1.**
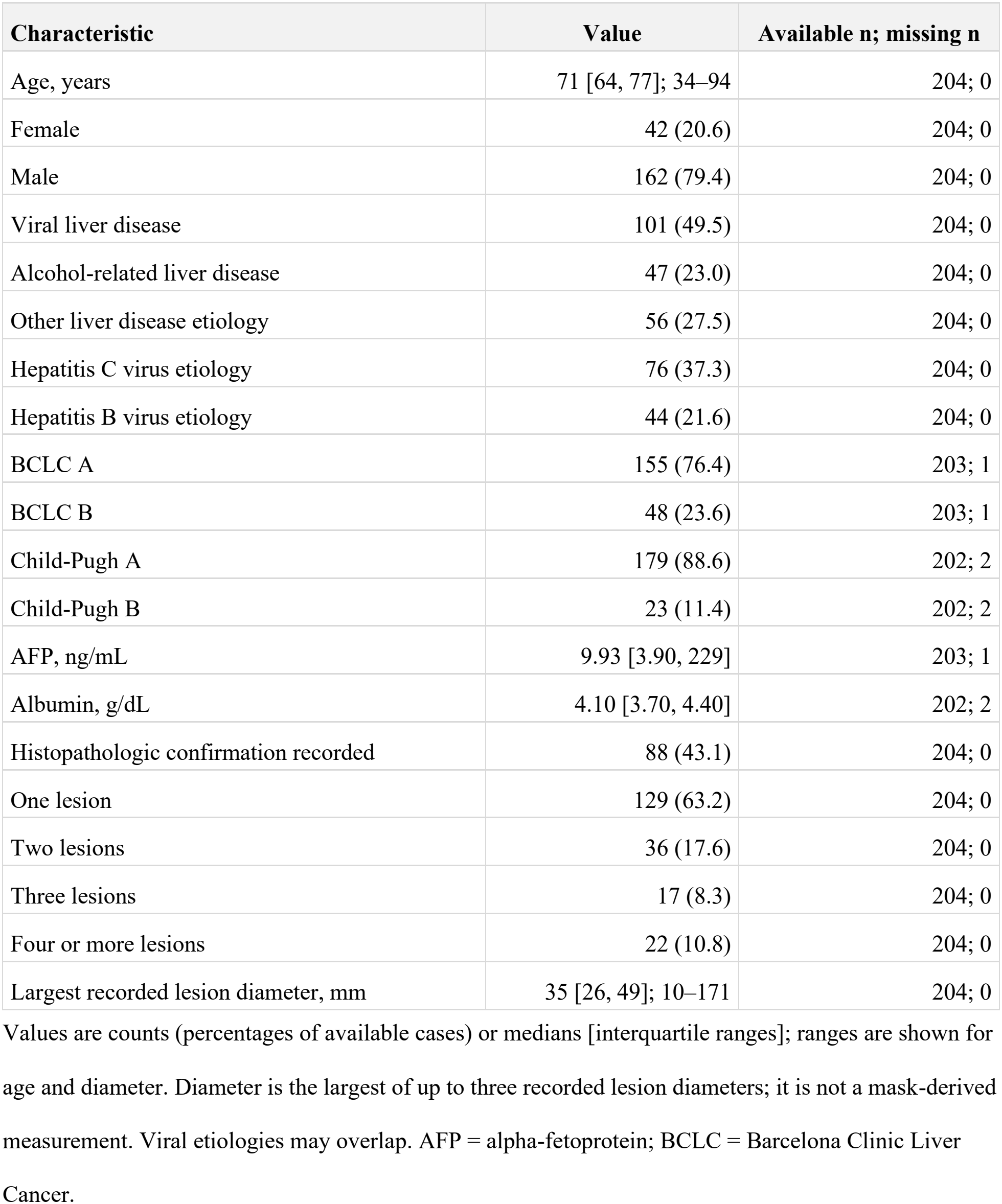
Baseline Characteristics of Patients Included in WAW-TACE-2.

Longitudinal follow-up comprised 1,420 records (729 imaging and 691 treatment events; see Table S8 for imaging categories), including liver transplantation in 50 patients and resection in five. There were 99 deaths and 105 censored observations. Median overall survival was 46.2 months (95% CI, 35.0–57.0), and median follow-up was 41.5 months (95% CI, 35.1–51.4).

### Imaging

The dataset comprises 2,745 RAW and 1,883 CLEAN MRI series (Table 2). The RAW collection met the operational protocol completeness criterion in 184 of 204 patients (90.2%). Figures 2 and 3 illustrate representative MRI series and annotation overlays. Contrast agents included gadobutrol (n = 105), gadobenate dimeglumine (n = 89), and gadoxetate disodium (n = 10). Hepatobiliary phase imaging was available in 94 patients in RAW and 89 in CLEAN. Diffusion-weighted imaging (n = 199) and apparent diffusion coefficient maps (n = 190) were available exclusively in RAW. Phase timing was available for all but one postcontrast series in each collection, and diffusion b values were available for 658 of 662 RAW diffusion-weighted series (Tables S3 and S4). Of the 1,883 released CLEAN series, 43 (2.3%) were flagged by automated liver-overlap screening and underwent targeted visual review (Technical Validation; see Figure S1 for a cross-phase example).

**Table 2.** MRI Sequence Availability by Release.

| **Sequence** | **RAW files** | **RAW patients, %** | **CLEAN files** | **CLEAN patients, %** |
|---|---|---|---|---|
| PRE (precontrast T1)* | 195 | 95.6 | 195 | 95.6 |
| CE01 (dynamic phase 1)* | 202 | 99.0 | 202 | 99.0 |
| CE02 (dynamic phase 2)* | 195 | 95.6 | 195 | 95.6 |
| CE03 (dynamic phase 3)* | 188 | 92.2 | 187 | 91.7 |
| CE04 (dynamic phase 4) | 145 | 71.1 | 144 | 70.6 |
| CE05 (additional dynamic phase) | 71 | 34.8 | 70 | 34.3 |
| AFTER05MIN (later postcontrast T1)* | 192 | 94.1 | 191 | 93.6 |
| HBP (hepatobiliary phase) | 94 | 46.1 | 89 | 43.6 |
| INPHASE (in-phase T1)* | 201 | 98.5 | 201 | 98.5 |
| OPPOSED (opposed-phase T1)* | 203 | 99.5 | 203 | 99.5 |
| T2AX_FS (axial fat-suppressed T2) | 198 | 97.1 | 197 | 96.6 |
| T2COR (coronal T2) | 9 | 4.4 | 9 | 4.4 |
| DWI | 662 | 97.5 | 0 | 0.0 |
| ADC | 190 | 93.1 | 0 | 0.0 |
| All sequences | 2,745 | 100.0 | 1,883 | 100.0 |

Percentages use all 204 patients per release. \* Required for operational completeness. RAW = native-space MRI; CLEAN = coregistered MRI; HBP = hepatobiliary phase; ADC = apparent diffusion coefficient; DWI = diffusion-weighted imaging.

**Figure 2.**
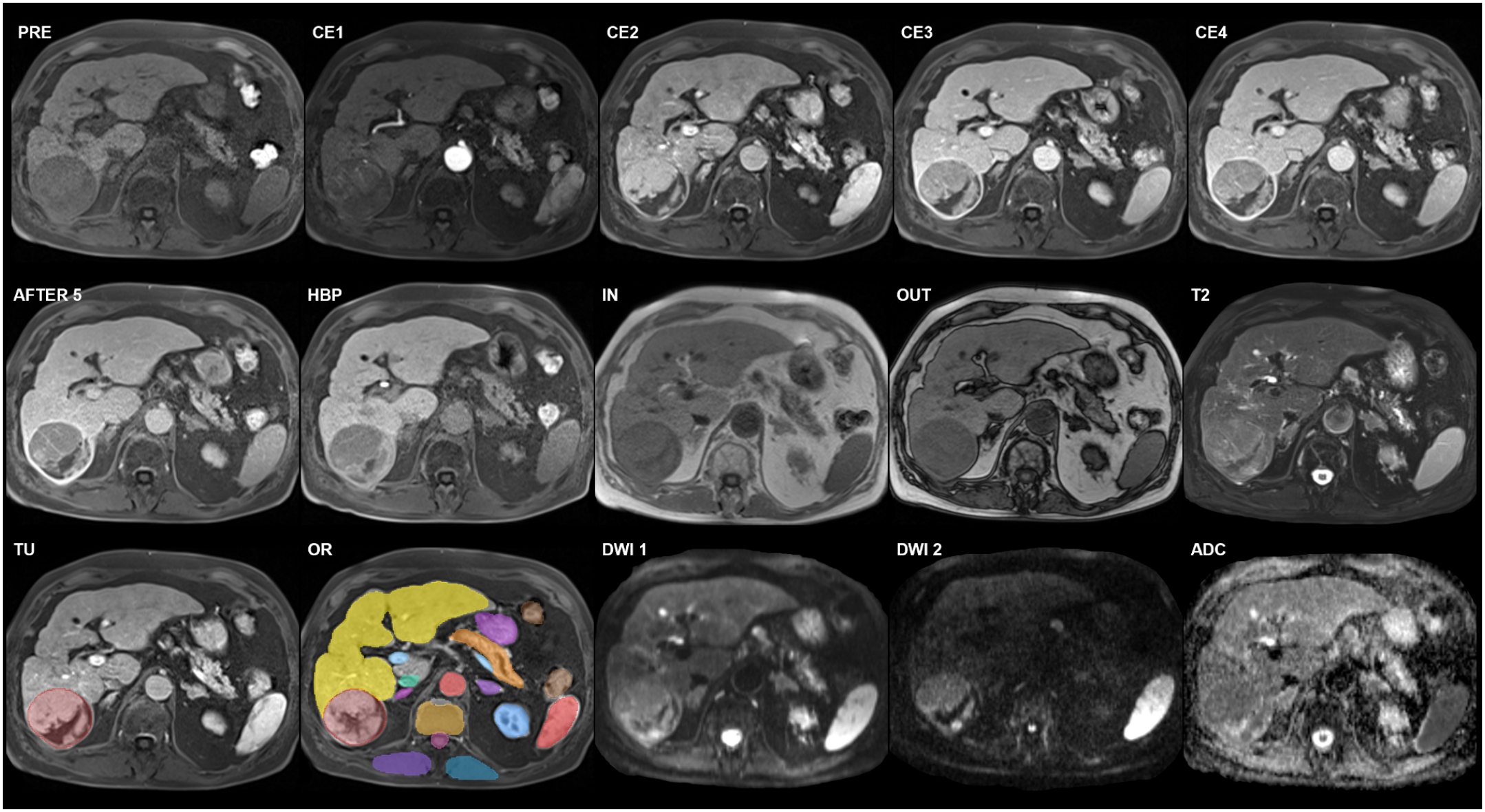
Representative multiparametric MRI case from the WAW-TACE-2 dataset. Patient 132 was an approximately 80-year-old male with a single LR-5 hepatocellular carcinoma in the right hepatic lobe. The panel shows pre-contrast T1-weighted imaging (PRE), first to fourth dynamic post-contrast phases (CE1–CE4), delayed post-contrast imaging (AFTER5), hepatobiliary phase (HBP), in-phase and opposed-phase T1-weighted imaging (IN, OUT), T2-weighted imaging (T2), expert tumor mask overlay (TU), automated organ segmentation overlay (OR), low- and high-b-value diffusion-weighted images (DWI 1, DWI 2), and apparent diffusion coefficient map (ADC).

**Figure 3.**
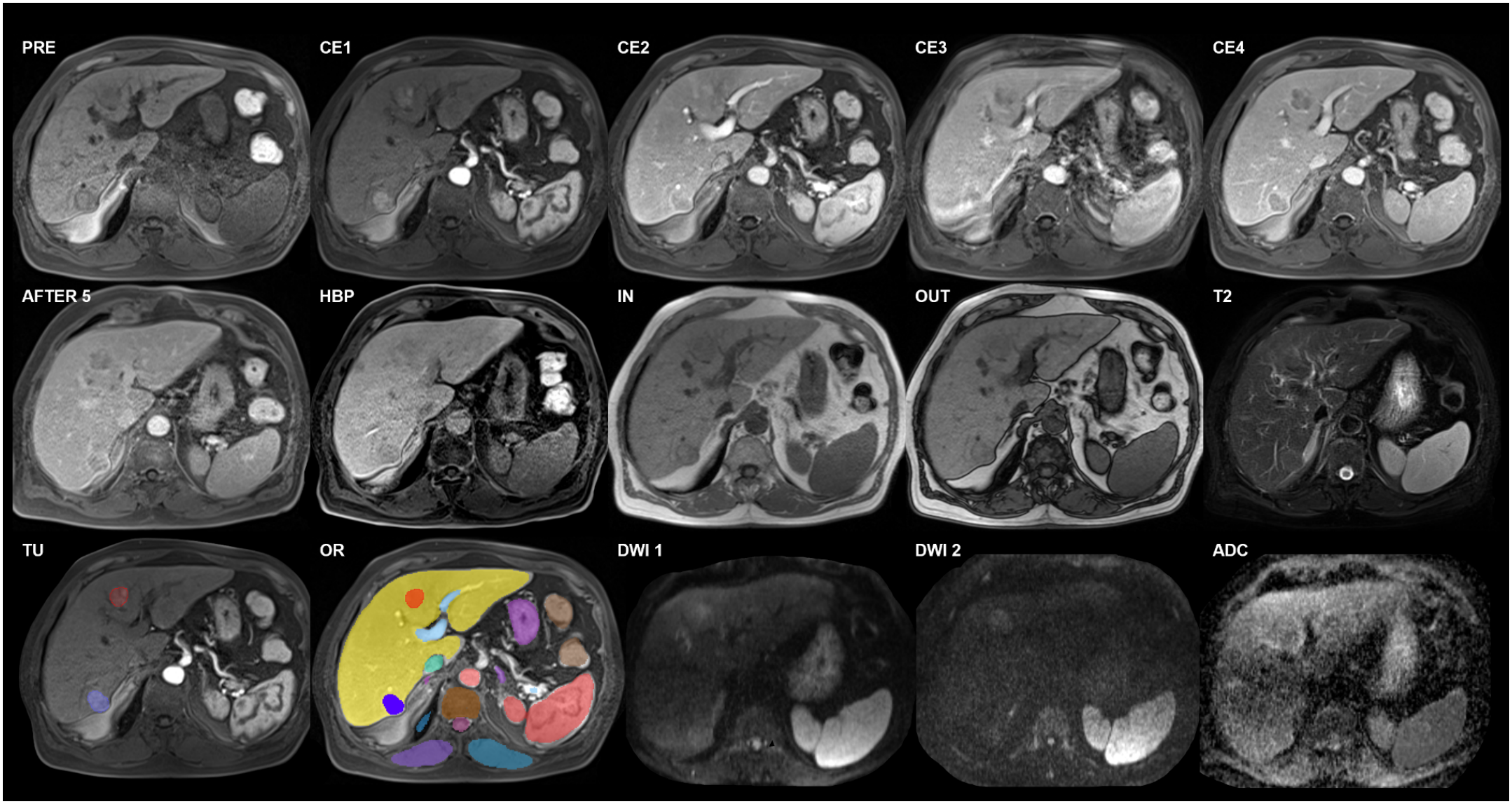
Representative multiparametric MRI case from the WAW-TACE-2 dataset. Patient 118 was an approximately 85-year-old male with three LR-5 hepatocellular carcinoma lesions. The panel shows pre-contrast T1-weighted imaging (PRE), first to fourth dynamic post-contrast phases (CE1–CE4), delayed post-contrast imaging (AFTER5), hepatobiliary phase (HBP), in-phase and opposed-phase T1-weighted imaging (IN, OUT), T2-weighted imaging (T2), expert tumor mask overlay (TU), automated organ segmentation overlay (OR), low- and high-b-value diffusion-weighted images (DWI 1, DWI 2), and apparent diffusion coefficient map (ADC).

### Segmentations

The dataset includes expert segmentations of 318 tumors from 204 patients, with paired masks from two readers (R1 and R2). One, two, and three lesions were segmented in 129 (63.2%), 36 (17.6%), and 39 (19.1%) patients, respectively. Median R1 tumor volume was 11.5 mL (IQR, 3.6–32.8 mL; range, 0.23– 1,702 mL). Across 318 matched segmentation pairs, median interreader Dice was 0.933 (IQR, 0.897– 0.949), and median HD95 was 1.82 mm (IQR, 1.49–2.16 mm). The dataset also includes 10,200 automated masks covering 50 anatomical structures per patient.

## Discussion

WAW-TACE-2 integrates pretreatment multiparametric MRI, paired expert tumor segmentations, automated multiorgan segmentations, and longitudinal clinical outcomes from 204 patients with hepatocellular carcinoma (HCC) treated with transarterial chemoembolization (TACE). Independent tumor segmentations demonstrated high interreader agreement (median Dice, 0.933). Previously published liver MRI datasets (17–132 patients) do not describe outcomes after TACE (7–9,12), whereas datasets with TACE outcomes (105 and 233 patients) are CT based (10,11). By linking pretreatment MRI with longitudinal imaging, treatment records, and registry-verified survival, WAW-TACE-2 enables investigation of the prognostic value of MRI-derived biomarkers beyond established clinical variables.

The availability of paired expert tumor annotations and automated multiorgan masks also supports segmentation benchmarking and quantitative imaging research.

This study had limitations. The single-center, MRI-selected cohort was predominantly early stage, and 50 patients subsequently underwent liver transplantation, limiting the generalizability of survival estimates. Imaging protocols varied, and operational protocol completeness in RAW was not achieved in 20 patients. Segmentation was limited to three lesions per patient and may not capture the entire tumor burden in multifocal disease. Registration implementation could not be fully verified, and automated organ masks were not manually corrected. Report-based follow-up may underestimate events occurring outside our institution.

In conclusion, WAW-TACE-2 provides a longitudinally annotated HCC MRI dataset integrating expert segmentations, clinical characteristics, treatment history, and survival outcomes. This resource supports the development and evaluation of quantitative imaging biomarkers and artificial intelligence methods for HCC, with subsequent multicenter validation required for clinical translation.

## Supporting information

Technical Validation

## Data Availability

The WAW-TACE-2 dataset, including deidentified MRI series, expert tumor segmentations, automated multiorgan masks, clinical data, longitudinal follow-up, imaging metadata, and accompanying documentation, is publicly available on Zenodo under the Creative Commons Attribution-NonCommercial 4.0 International (CC BY-NC 4.0) license at https://doi.org/10.5281/zenodo.24542854.

https://zenodo.org/records/24542854

## Data Availability

Data generated by the authors or analyzed during the study are available at: Zenodo (WAW-TACE-2; release DOI: 10.5281/zenodo.24542854; dataset DOI: 10.5281/zenodo.20544499). The files are openly available under the Creative Commons Attribution-NonCommercial 4.0 International license.

## Supplemental Material

The supplemental tables describe acquisition parameters and clinical variables. Technical Validation reports quality control for the images, masks, linked data, and deidentification, including tumor contour agreement (Table S6).

