## Supplementary Materials for "WAW-TACE-2: A Multiparametric MRI Dataset of Hepatocellular Carcinoma with Tumor Segmentations and Outcomes after Chemoembolization"

#### Table S1. Definitions of Clinical Variables

| Variable | Description |
| --- | --- |
| patient_id | Anonymized patient identifier. |
| age | Age at the index date (years). |
| gender_woman | Female sex (0 = no, 1 = yes). |
| death | Vital status at the end of follow-up (0 = alive or censored, 1 = deceased). |
| etiology_mixed | Co-occurrence of more than one chronic liver disease etiology (0 = no, 1 = yes). |
| etiology_HCV | Hepatitis C virus infection (0 = no, 1 = yes). |
| etiology_HBV | Hepatitis B virus infection (0 = no, 1 = yes). |
| etiology_alcoholic | Alcohol-related cirrhosis (0 = no, 1 = yes). |
| etiology_NASH | Nonalcoholic steatohepatitis (NASH) etiology (0 = no, 1 = yes). |
| etiology_cryptogenic | Cryptogenic cirrhosis etiology (0 = no, 1 = yes). |
| etiology_infectious | HBV and/or HCV infection (0 = no, 1 = yes). |
| etiology_noninfectious | Absence of HBV and HCV infection (0 = no, 1 = yes). |
| lesions_number | Number of HCC lesions; values of 4 denote four or more lesions. |
| lesion1_localisation | Liver segment or segments containing lesion 1. |
| lesion1_diameter | Maximum diameter of lesion 1 (mm). |
| lesion1_LIRADS | LI-RADS category assigned to lesion 1. Not assignable indicates that the lesion was assessed but a LI-RADS category could not be assigned because one or more required MRI sequences were unavailable. |
| lesion2_localisation | Liver segment or segments containing lesion 2. |
| lesion2_diameter | Maximum diameter of lesion 2 (mm). |
| lesion2_LIRADS | LI-RADS category assigned to lesion 2. Not assignable indicates that the lesion was assessed but a LI-RADS category could not be assigned because one or more required MRI sequences were unavailable; empty if lesion 2 was not recorded. |
| lesion3_localisation | Liver segment or segments containing lesion 3. |
| lesion3_diameter | Maximum diameter of lesion 3 (mm). |
| lesion3_LIRADS | LI-RADS category assigned to lesion 3. Not assignable indicates that the lesion was assessed but a LI-RADS category could not be assigned because one or more required MRI sequences were unavailable; empty if lesion 3 was not recorded. |
| biopsy | Histopathologic confirmation of HCC (0 = no, 1 = yes). |
| lab_albumin | Serum albumin concentration (g/dL). |
| lab_creatinine | Serum creatinine concentration (mg/dL). |
| lab_bilirubin | Serum total bilirubin concentration (mg/dL). |
| lab_afp | Serum alpha-fetoprotein concentration (ng/mL). |
| lab_inr | International normalized ratio |
| lab_alt | Serum alanine aminotransferase activity (U/L). |
| tace_number | Total number of TACE sessions. |
| lesion_dia_30 | Whether any recorded lesion diameter exceeded 30 mm (0 = no, 1 = yes). |
| bclc | Barcelona Clinic Liver Cancer stage (0 = stage A, 1 = stage B). |
| survival_time | Time from the index date (first TACE) to death or last follow-up (days). |
| etiology | Grouped chronic liver disease etiology: virus, alcoholic, or other. |
| hap_score | Hepatoma Arterial-embolisation Prognostic (HAP) score (0-4): one point each for albumin <36 g/L, AFP >400 ng/mL, bilirubin >17 μmol/L, and maximum tumor diameter >7 cm (https://pubmed.ncbi.nlm.nih.gov/23857958/). In the 200 complete records, both the largest and the first recorded lesion diameters reproduced the reported scores. |
| mhap_2 | Modified HAP-II score: HAP criteria plus tumor number >=2 (https://pubmed.ncbi.nlm.nih.gov/26013186/). |

| Variable | Description |
| --- | --- |
| albi_tae | ALBI-TAE score: ALBI grade, AFP >200 ng/mL, and up-to-11 criteria (https://pubmed.ncbi.nlm.nih.gov/31319016/). |
| 6_12 | Continuous Six-and-Twelve score. |
| 6_12_score | Six-and-Twelve score category (0, 1, or 2). |
| ascites | Presence of ascites (0 = no, 1 = yes). |
| cps_num | Child-Pugh score (5-15), calculated assuming absence of hepatic encephalopathy. |
| cps | Child-Pugh class (1 = class A, 2 = class B, 3 = class C). |
| missing_values | NA denotes an unavailable source value or a score that could not be calculated because one or more required inputs were unavailable. In LI-RADS fields, Not assignable indicates that the lesion was assessed but a category could not be assigned because one or more required MRI sequences were unavailable. Empty cells are used only for lesion-specific fields when the corresponding lesion was not recorded. |

#### Table S2. RAW MRI Sequence Parameters

| Sequence | Files | Patients | Slices | Thickness (mm) | Pixel spacing (mm) | Rows | Columns | TR (ms) | TE (ms) | Flip (deg) | Field (T) |
|---|---|---|---|---|---|---|---|---|---|---|---|
| PRE | 195 | 195 | 22–200 | 2–8 | 0.59–1.64 | 256–640 | 160–640 | 2.94–160 | 1.1–4.77 | 9–90 | 1.5, 3 |
| CE01 | 202 | 202 | 22–200 | 2.5–10 | 0.59–1.64 | 256–640 | 160–640 | 2.94–150 | 1.1–4.9 | 9–80 | 1.5, 3 |
| CE02 | 195 | 195 | 22–200 | 2.5–10 | 0.59–1.64 | 256–640 | 160–640 | 2.94–182.69 | 1.1–4.31 | 9–90 | 1.5, 3 |
| CE03 | 188 | 188 | 26–200 | 2.5–10 | 0.59–1.64 | 256–640 | 160–640 | 2.94–120 | 1.1–4.77 | 9–90 | 1.5, 3 |
| CE04 | 145 | 145 | 48–179 | 2.5–10 | 0.59–1.64 | 256–640 | 192–640 | 3–6.83 | 1.1–4.17 | 9–15 | 1.5, 3 |
| CE05 | 71 | 71 | 72–179 | 2–5.6 | 0.59–1.48 | 256–640 | 192–640 | 3.05–6.26 | 1.1–3.13 | 9–15 | 1.5, 3 |
| AFTER05MIN | 192 | 192 | 23–200 | 2.5–8 | 0.59–1.68 | 256–640 | 160–560 | 2.77–224 | 1.1–4.86 | 9–90 | 1.5, 3 |
| HBP | 94 | 94 | 64–180 | 2.5–5 | 0.59–1.68 | 256–640 | 160–540 | 2.77–6.88 | 1.1–2.62 | 9–12 | 1.5, 3 |
| INPHASE | 200 | 200 | 22–280 | 2–8 | 0.59–1.72 | 256–640 | 176–576 | 3.19–240 | 1.23–5.04 | 9–90 | 1.5, 3 |
| OPPOSED | 202 | 202 | 22–280 | 2–8 | 0.59–1.72 | 256–640 | 176–576 | 3.29–240 | 1.15–4.77 | 9–85 | 1.5, 3 |
| T2AX_FS | 185 | 185 | 4–100 | 1.5–8 | 0.52–1.64 | 256–768 | 176–672 | 429.61–13333.3 | 60–299.2 | 90–180 | 1.5, 3 |
| T2COR | 7 | 7 | 30–52 | 5–6 | 0.89–1.56 | 256–480 | 256–480 | 984–10000 | 80–116 | 90–180 | 1.5, 3 |
| DWI | 662 | 199 | 15–80 | 3–8 | 0.78–2.53 | 114–512 | 114–512 | 1226–60000 | 42.4–99.44 | 90–160 | 1.5, 3 |
| ADC | 190 | 190 | 22–80 | 3–7.2 | 0.91–2.38 | 160–440 | 120–384 | 1226–25000 | 48–93 | 90 | 1.5, 3 |

Values are minimum to maximum over available metadata. Seventeen of 2,745 files were outside the sequence-parameter QC thresholds for this table (T1: TR $>$ 500 ms or TE $>$ 20 ms; T2 or diffusion: TE $<$ 20 ms) and were omitted from the summary, not the release. TE = 0 was treated as missing. Geometry uses the first three dimensions and the largest spacing as the slice axis. Table S5 shows full file availability.

### Table S3. Phase Timing Relative to Precontrast MRI

#### A. Dynamic and delayed phases

| Phase | RAW, n/N | RAW median (range), s | CLEAN, n/N | CLEAN median (range), s |
|---|---|---|---|---|
| CE01 | 201/202 | 74 (29–249) | 201/202 | 74 (29–249) |
| CE02 | 195/195 | 97 (61–269) | 195/195 | 97 (61–269) |
| CE03 | 188/188 | 123 (85–329) | 187/187 | 123 (85–329) |
| CE04 | 145/145 | 154 (108–353) | 144/144 | 154 (108–353) |
| CE05 | 71/71 | 167 (128–346) | 70/70 | 167 (128–346) |
| AFTER05MIN | 192/192 | 410 (125–1006) | 191/191 | 410 (125–1006) |

Offsets are in seconds relative to the precontrast acquisition, not injection. n/N is the number with an offset out of the total in that group. One CE01 file in each release has no single offset.

#### B. Hepatobiliary phase by contrast agent

| Contrast agent | RAW, n/N | RAW median (range), s | CLEAN, n/N | CLEAN median (range), s |
|---|---|---|---|---|
| Primovist | 10/10 | 1342 (1272–1413) | 8/8 | 1342 (1272–1413) |
| MultiHance | 84/84 | 4762 (4513–5000) | 81/81 | 4762 (4513–5000) |

### Table S4. Diffusion Weighting in the RAW Release

| b-value ($s/mm^2$) | RAW DWI series, n |
|---|---|
| 0 | 54 |
| 50 | 147 |
| 100 | 10 |
| 400 | 136 |
| 500 | 22 |
| 800 | 168 |
| 1000 | 38 |
| 1200 | 76 |
| 1500 | 7 |
| Not available | 4 |

B-values are listed for 658 of 662 RAW diffusion-weighted series. ADC maps are not included in this table. CLEAN contains neither DWI nor ADC.

### Table S5. MRI Availability, Scanners, and Contrast Agents

#### A. Sequence Availability

| Sequence label | RAW files | RAW patients, % | CLEAN files | CLEAN patients, % |
| --- | --- | --- | --- | --- |
| PRE (Precontrast T1)* | 195 | 95.6 | 195 | 95.6 |
| CE01 (Dynamic phase 1)* | 202 | 99.0 | 202 | 99.0 |
| CE02 (Dynamic phase 2)* | 195 | 95.6 | 195 | 95.6 |
| CE03 (Dynamic phase 3)* | 188 | 92.2 | 187 | 91.7 |
| CE04 (Dynamic phase 4) | 145 | 71.1 | 144 | 70.6 |
| CE05 (Additional dynamic phase) | 71 | 34.8 | 70 | 34.3 |
| AFTER05MIN (Later postcontrast T1)* | 192 | 94.1 | 191 | 93.6 |
| HBP (hepatobiliary phase) | 94 | 46.1 | 89 | 43.6 |
| INPHASE (In-phase T1)* | 201 | 98.5 | 201 | 98.5 |
| OPPOSED (Opposed-phase T1)* | 203 | 99.5 | 203 | 99.5 |
| T2AX_FS (Axial fat-suppressed T2) | 198 | 97.1 | 197 | 96.6 |
| T2COR (Coronal T2) | 9 | 4.4 | 9 | 4.4 |
| DWI | 662 | 97.5 | 0 | 0.0 |
| ADC (ADC map) | 190 | 93.1 | 0 | 0.0 |

#### B. MRI Scanners

| Manufacturer | Scanner model | Patients, n (%) |
| --- | --- | --- |
| Siemens Healthineers | Avanto (1.5 T) | 146 (71.6) |
| GE HealthCare | Signa (1.5 T) | 35 (17.2) |
| Canon Medical Systems (formerly Toshiba) | Vantage (1.5 T) | 8 (3.9) |
| Philips Healthcare | Ingenia (3.0 T) | 7 (3.4) |
| Philips Healthcare | Ingenia (1.5 T) | 4 (2.0) |
| GE HealthCare | Signa (3.0 T) | 4 (2.0) |

#### C. Contrast Agents

| Contrast agent | Patients, n (%) |
| --- | --- |
| Primovist | 10 (4.9) |
| MultiHance | 89 (43.6) |
| Gadovist | 105 (51.5) |

Patients are counted once per sequence group; percentages use $n = 204$. * Required sequence groups for operational completeness. HBP = hepatobiliary phase; DWI = diffusion-weighted imaging; ADC = apparent diffusion coefficient.

Scanner model names and field-strength classifications were harmonized across the imaging metadata.

Contrast-agent frequencies are reported per patient ($N = 204$).

#### Longitudinal Reporting

The four annotation fields describe treatment response at the treated site, imaging findings, current disease activity, and longitudinal disease course. After transplantation, treatment response was coded as not applicable; disease activity and longitudinal course were assessed separately.

Of 525 nonbaseline imaging entries, 366 followed locoregional therapy, 150 followed transplantation, and nine represented other pre-TACE imaging. Annotation validation and quality control are described in Technical Validation.

#### Tumor Contour Agreement

The release includes 636 tumor masks: 318 for reader 1 (R1) and 318 for reader 2 (R2), paired for the same 318 lesions. Interreader agreement and targeted quality control are reported in Technical Validation (Table S6).

#### Table S7. Selected Liver and HCC Imaging Resources

| Resource | Patients | Imaging | Annotations | Clinical data and outcomes |
| --- | --- | --- | --- | --- |
| Duke Liver Dataset [1] | 105 | Liver MRI | Liver masks; series labels | Cirrhosis imaging cohort; no longitudinal TACE outcomes described |
| ATLAS [2] | 90 | Contrast-enhanced MRI | Liver and HCC masks | Pretreatment radioembolization cohort; longitudinal outcomes not described |
| LiverHccSeg [3] | 17; 14 with tumor masks | Multiphase MRI | Two-reader liver and tumor contours | Selected clinical and imaging variables; no longitudinal TACE outcomes described |
| HCC-TACE-Seg [4] | 105 | Pre- and post-TACE CT | Tumor and organ contours in a subset | Clinical data, time to progression, and overall survival |
| WAW-TACE [5] | 233 | Pretreatment multiphase CT | Tumor and organ masks; radiomics | Baseline clinical data, progression-free and overall survival |
| OpenSwissHCC [6] | 132; 63 with HCC | Multiparametric DCE MRI | Liver and lesion masks; interphase transforms | HCC status, LI-RADS and lesion imaging features |
| WAW-TACE-2 | 204 | Pretreatment multiparametric MRI | Paired two-reader tumor masks; automated multiorgan masks. | Baseline clinical data, overall survival, and longitudinal imaging and treatment tables |

Selected resources are shown for context. The descriptions refer to the cited release, not to every related collection.

[1] Macdonald et al. doi:10.1148/ryai.220275. [2] Quinton et al. doi:10.3390/data8050079. [3] Gross et al. doi:10.1016/j.dib.2023.109662. [4] The Cancer Imaging Archive, HCC-TACE-Seg collection: https://www.cancerimagingarchive.net/collection/hcc-tace-seg/. [5] Bartnik et al. doi:10.1148/ryai.240296. [6] Cazzagon V, Monnin K, Girardet R, et al. Scientific Data. 2026. doi:10.1038/s41597-026-08506-3.

#### Table S8. Released Follow-Up Imaging Categories

| Field | Released categories, number of records |
| --- | --- |
| Treatment response | nonviable (199); not_applicable (161); viable (157); not_evaluable (8) |
| Disease activity | no_active_disease (293); active_disease (212); equivocal (17); not_assessable (2); not_applicable (1) |
| Longitudinal course | stable (281); improved (120); worse_progression (97); mixed_response (18); unclear (8); not_applicable (1) |

The 525 nonbaseline imaging entries contribute one record to each field. Treatment response describes the treated site when applicable. Disease activity describes current findings; longitudinal course describes change over time. Stable disease course can coexist with active disease. The finding summary is free text.
