## Supplementary material for "WAW-TACE-2: A Multiparametric MRI Dataset of Hepatocellular Carcinoma with Tumor Segmentations and Outcomes after Chemoembolization": Technical Validation

Supplemental Material for WAW-TACE-2

Validation addressed seven aspects of the 204-patient dataset. Structural checks established file and record consistency, not anatomic accuracy. Tumor contour agreement was evaluated using paired segmentations from two radiologists, both included in the release.

### 1. Imaging Quality Control

The dataset contains 2,745 native-space MRI series (RAW) and 1,883 coregistered series (CLEAN). All 4,628 imaging records matched exactly one archive member by archive and path. RAW, CLEAN, and the clinical table contained the same patient identifiers. The seven-group RAW completeness criterion was met in 184 of 204 patients (90.2%). It required in-phase, opposed-phase, precontrast, three dynamic postcontrast groups, and a delayed group. Diffusion and hepatobiliary phase imaging were not required. Diffusion-weighted images and apparent diffusion coefficient maps were available in RAW only.

The metadata listed offsets for 1,086 of 1,087 RAW and 1,077 of 1,078 CLEAN postcontrast series. The multivolume RAW CE01 file and its CLEAN counterpart had no single offset. The RAW metadata listed b-values for 658 of 662 diffusion-weighted series. See Tables S3 and S4.

During cohort selection, 26 of 301 screened patients were excluded for imaging quality reasons. Precontrast imaging was available for 195 patients in each MRI collection. Series-level prevalence of motion, other artifacts, or discarded acquisitions was not established. Inventory checks did not verify individual acquisition parameters against original scanner records.

### 2. Image Registration Quality Assessment

Of the 1,883 released CLEAN series, 43 (2.3%) from 29 patients were flagged by automated liver-overlap screening and underwent targeted visual review. Liver overlap depends on image coverage and mask quality and does not establish local anatomic alignment.

One reader compared liver landmarks and the lesion region in all 43 flagged series with an alternate CLEAN series from the same patient in multiplanar views (see Figure S1 for a cross-phase example). One showed adequate alignment, 24 had minor misalignment that did not preclude assessment near the lesion, 13 had major misalignment (10 primarily due to global shift and three to motion or other artifacts), and five were not evaluable. These results apply only to the flagged subset. Target registration error was not measured.

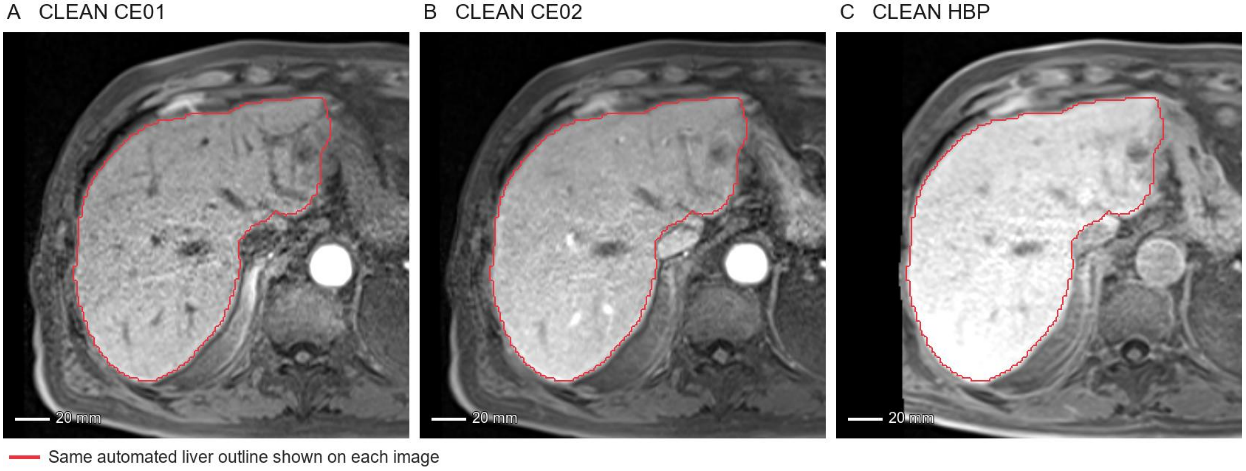


Figure S1. Cross-phase comparison of coregistered liver MRI. A and B, dynamic contrast-enhanced images (CE01 and CE02). C, hepatobiliary phase image (HBP). All images are displayed in the same physical plane. The red line shows the same automated liver contour in each panel as a spatial reference. Scale bars, 20 mm.

### 3. Tumor Contour Agreement

The analysis included all 318 lesion pairs from 204 patients, matched by patient and lesion identifier. The Dice coefficient summarized overlap, with comparison on the second-reader grid. For the supplementary distance analysis, boundary voxel centers were identified using six-neighbor erosion in each stored mask's native mask grid and mapped to physical coordinates using its affine. HD95 was the larger of the two directional 95th percentiles of nearest-boundary distances, in millimeters. Native-grid volumes were computed from foreground counts and affine voxel volume. The signed difference was second-reader minus first-reader volume; the absolute relative difference used first-reader volume as the denominator.

The readers assessed lesions independently. Targeted review of three low-overlap pairs led to two R2 revisions. During subsequent quality control, R2 reviewed 45 flagged lesions with R1 contours available, revised 19 segmentations, and retained 26. R1 contours were unchanged and no pairs were excluded. After review, one pair had Dice below 0.50 and none had zero overlap. Postreview agreement does not represent fully blinded interreader reproducibility.

### Table S6. Descriptive Tumor Contour Agreement

| Measure | Before Targeted Review | After All Reviews |
| --- | --- | --- |
| Mean Dice | 0.9101 | 0.9155 |
| Dice, median (IQR) | 0.9309 (0.8984-0.9493) | 0.9329 (0.8972-0.9493) |
| Pairs with Dice <0.50 | 3/318 | 1/318 |
| HD95, mm, median (IQR) | 1.79 (1.48-2.13) | 1.82 (1.49-2.16) |
| Absolute volume difference, mL, median (IQR) | 0.52 (0.19-1.23) | 0.52 (0.19-1.32) |
| Signed volume difference, mL, median (IQR) | -0.06 (-0.53-0.45) | -0.06 (-0.55-0.44) |
| Absolute relative volume difference, %, median (IQR) | 4.42 (2.17-9.79) | 4.40 (2.16-9.79) |

IQR = interquartile range. The calculation retained all lesions and did not discard separated mask components.

After review, three pairs had HD95 greater than 10 mm (range, 14.88-97.11 mm). In two pairs, only one mask contained a spatially separate foreground component. This does not establish that the component was anatomically incorrect.

### 4. Organ Segmentation Quality

TotalSegmentator MRI (total_mr) generated 50 masks per patient from one CLEAN contrast-enhanced image: CE02 for 195 patients and CE01 for the other nine. The outputs were not manually corrected. Each patient had the same set of 50 label files. All 10,200 mask payloads decompressed and contained a three-dimensional binary array with finite, nonsingular spatial geometry.

Of 10,200 label files, 5,990 contained foreground and 4,210 were empty (41.3%). An empty mask is not automatically a segmentation error: the named structure may be outside the acquired field of view. Conversely, a nonempty binary mask is not evidence of anatomic correctness. Anatomic acceptability rates and frequencies of error types were not measured.

All liver and spleen masks had foreground (204 of 204 for each label), whereas all brain and femur labels were empty (204 of 204 for each label). The number of label files therefore does not equal the number of segmented structures visible on MRI.

### 5. Clinical and Longitudinal Data Validation

The longitudinal dataset contains 1,420 unique records: 729 imaging entries (204 baseline MRI and 525 nonbaseline) and 691 treatment events. A locally deployed language model assisted preliminary annotation and summarization of available imaging reports. Manual review assessed consistency across four fields: treatment response, imaging findings, current disease activity, and longitudinal disease course.

Of 512 nonbaseline imaging events included in the review comparison, 277 (54.1%) were revised: 245 had structured label changes and 32 had summary-only changes. Of 525 released nonbaseline records, the 486 with a unique match agreed in all four fields. Source reports, examination dates, and modalities were reviewed for 33 external examinations; this source verification could not be replicated from the released tables alone. Six other examinations could not be matched.

These checks assessed annotation consistency and data integrity, not diagnostic accuracy. Accuracy against an independent source reference and interreader agreement were not quantified. Report-derived annotations should not be interpreted as prospectively assigned imaging response assessments.

### 6. Data Integrity and Survival Validation

The archive inventory and clinical and longitudinal patient identifiers were reconciled. The clinical table contained 204 unique patients. There were no missing survival times or status indicators. Among selected baseline fields, albumin was missing in 2 of 204 records, alpha-fetoprotein in 1 of 204, and Barcelona Clinic Liver Cancer stage in 1 of 204. Absent second or third lesion entries are structurally inapplicable when fewer lesions were recorded and were not interpreted as missing baseline measurements.

Overall survival was measured from the first transarterial chemoembolization to death from any cause or censoring at the last documented follow-up. Follow-up incorporated the latest documented imaging or treatment events, where applicable. Transplantation and resection did not trigger censoring. No released longitudinal event was dated after the recorded survival endpoint. A common registry cutoff date was not verified.

There were 99 deaths and 105 censored observations. Median overall survival by Kaplan-Meier was 46.2 months (95% CI, 35.0-57.0); median follow-up by reverse Kaplan-Meier was 41.5 months (95% CI, 35.1-51.4). Confidence intervals for medians were obtained by inversion of pointwise Greenwood log-log intervals. Data integrity assessment included archive inventory and metadata consistency checks but not comprehensive payload-level checksum verification.

### 7. Dataset De-identification

De-identification checks covered archive member names, headers of all 4,628 MRI series, 10,200 organ masks and 636 tumor masks (318 R1 and 318 R2), and associated metadata, tabular fields, and documentation. The checks screened for direct patient identifiers, calendar dates, contact information, and identifying paths. Follow-up text screening covered all released imaging records, including 396 distinct finding summaries. No direct patient identifiers were detected in the material screened.

RAW NIfTI headers do not contain converter clock fields or auxiliary free-text comments. Header de-identification preserved voxel data and spatial geometry. Released metadata express relative phase timing in whole seconds.

Visual assessment covered 84 sections from 22 released MRI series, representing six scanner models, both MRI collections, and all seven volumes of the multivolume RAW series. No burned-in patient identifiers were observed in the sampled sections. Potential linkage to external data sources was not assessed.
